# Genetic dissection of primary open-angle glaucoma in East Asians using GWAS-by-subtraction reveals distinct cellular and regulatory architecture

**DOI:** 10.64898/2026.12.08.26369924

**Authors:** Qinnan Zhu, Yuze Mi, Qiaojie Hua, Jinrui Zhang, Tao Wang, Chenmin Wang, Qiangjie Huang, De-Fu Chen, Yuanbo Liang

## Abstract

Primary open-angle glaucoma (POAG) reflects intraocular pressure (IOP)-dependent and IOP-independent mechanisms, but the genetic basis of IOP-independent susceptibility remains poorly understood in East Asians. Here, we applied genome-wide association study (GWAS)-by-subtraction within genomic structural equation modeling to ancestry-matched East Asian POAG and IOP summary statistics. We identified 9 independent lead variants across 7 loci for the IOP-independent component and 14 signals across 8 loci for the IOP-shared component. IOP-independent effect estimates were concordant across three alternative analyses. This component was genetically correlated with refractive error and implicated vascular endothelial cells in the ocular posterior segment. The IOP-shared component correlated with blood-pressure traits and implicated fibroblast, ACTA2-positive, astrocytic, and immune populations. Immune-cell colocalization identified 8 strong gene–cell-type signals across 6 IOP-independent loci. In longitudinal follow-up, missense variants rs33912345 (*SIX6*) and rs1048661 (*LOXL1*) were associated with faster visual-field decline. These findings reveal distinct biological features of POAG susceptibility beyond IOP elevation.

## Introduction

Primary open-angle glaucoma (POAG) spans a broad range of intraocular pressure (IOP). Although IOP is the major modifiable risk factor for POAG and the principal target of treatment, glaucomatous optic neuropathy can develop in the absence of conventionally elevated IOP^1^. This pattern is particularly evident in East Asian populations^2^. In the population-based Tajimi Study, 92% of individuals with POAG had IOP ≤21 mmHg^3^, and normal-tension glaucoma (NTG) accounts for a substantial proportion of open-angle glaucoma (OAG) across several Asian populations^2,4,5^. Nevertheless, IOP reduction slows disease progression even in NTG^6^. These observations suggest that susceptibility to glaucomatous damage is not determined by IOP alone.

Genome-wide association studies (GWASs) have revealed an increasingly complex genetic architecture underlying POAG susceptibility. A cross-ancestry meta-analysis of 34,179 cases and 349,321 controls identified 127 POAG loci^7^, and subsequent multitrait analysis incorporating IOP and vertical cup-to-disc ratio expanded this number to 312 independent loci^8^. These studies demonstrated extensive genetic sharing among POAG, IOP, and optic nerve head (ONH) morphology, but conventional POAG GWASs do not distinguish IOP-related from IOP-independent genetic effects. Clinical stratification by IOP does not fully resolve this distinction: NTG and high-tension glaucoma show substantial genetic correlation (*r*_g_ = 0.84), with risk loci shared across the two subtypes and persistent effects of IOP-related loci in NTG^9^. Thus, NTG should not be regarded as a genetic proxy for the IOP-independent component of POAG.

GWAS-by-subtraction provides a framework for disentangling correlated genetic effects^10,11^. Using genomic structural equation modeling (Genomic SEM), Huang and colleagues partitioned European-ancestry POAG liability into IOP-dependent and non-IOP-dependent components and identified 17 independent variants associated with the latter^12^. Subsequent Genomic SEM analyses integrating glaucoma with related ocular endophenotypes further supported this genetic framework but were likewise based on European-ancestry GWASs^13^. Large ancestry-matched resources are now available in East Asian populations. The East Asian component of a multi-ancestry POAG meta-analysis included 6,935 cases and 39,588 controls^7^, while the Tohoku Medical Megabank Organization (ToMMo) reported population-based IOP GWAS data from 22,150 Japanese participants, with a further independent cohort of 11,302 participants^14^. The combined analysis identified 4 previously unreported IOP loci^14^. Whether POAG liability can be similarly decomposed with respect to IOP in East Asian populations, however, remains unresolved.

Here, we applied GWAS-by-subtraction to East Asian POAG and Japanese IOP GWAS summary statistics to resolve IOP-shared and IOP-independent components of POAG genetic liability. We compared their genetic architectures and relationships with ocular and systemic phenotypes and integrated component-specific signals with single-cell transcriptomic and regulatory quantitative trait locus (QTL) data. This ancestry-matched framework enabled us to examine whether the POAG–IOP genetic architecture delineated in European populations is recapitulated in East Asians and to characterize the phenotypic, cellular, and regulatory features of the resulting genetic components.

## Results

### GWAS-by-subtraction identifies genome-wide significant signals for the IOP-independent component of East Asian POAG

POAG and IOP were positively genetically correlated in the East Asian datasets (*r*_g_ = 0.358, standard error (SE) = 0.091). GWAS-by-subtraction identified 360 genome-wide significant variants associated with the IOP-independent component of POAG (*P* < 5 × 10⁻⁸), corresponding to 9 independent lead SNPs across 7 FUMA-defined genomic risk loci (Figure 2; Table 1). The SNP heritability (*h²*_SNP_) of the IOP-independent component estimated by LDSC was 12.9%, with no evidence of inflation of test statistics due to population structure (LDSC intercept = 1.019).

**Figure 1.**
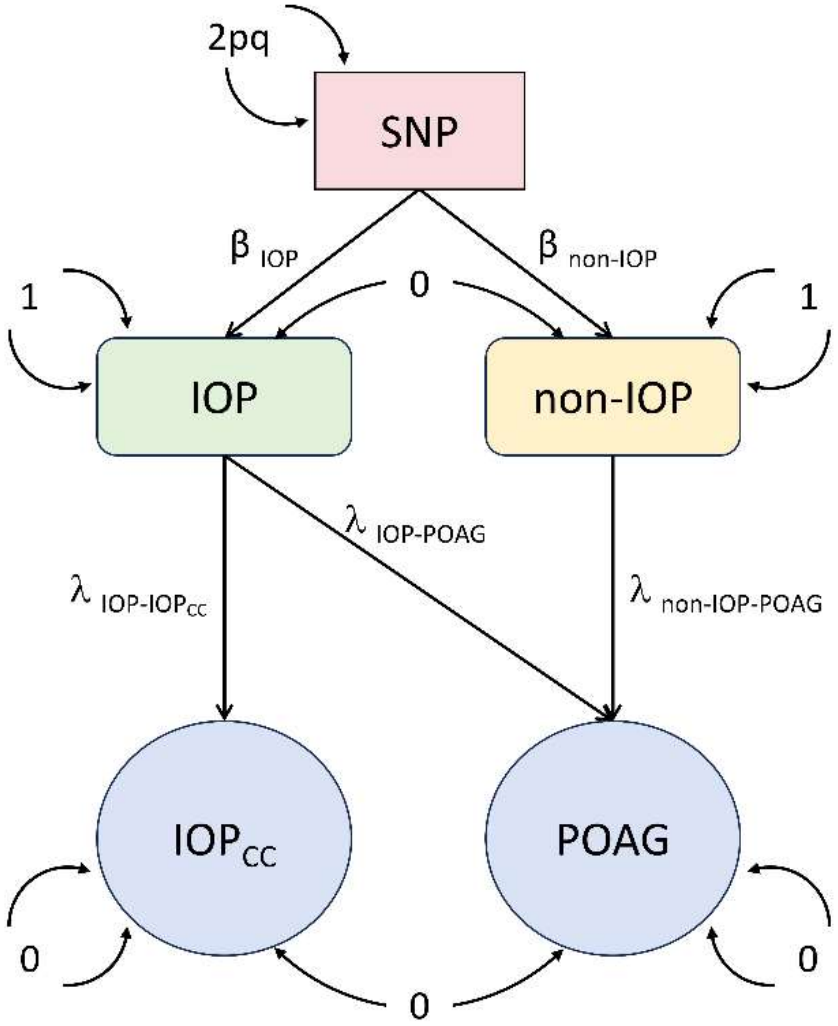
Schematic representation of the Genomic SEM model used for GWAS-by-subtraction. The measured variables SNP, IOPcc, and POAG correspond to SNP genotype, corneal-compensated intraocular pressure, and POAG case-control status, respectively. Two latent variables, labeled IOP and non-IOP, represent the IOP-shared and IOP-independent genetic components. Straight arrows indicate model paths, whereas curved arrows indicate variances or covariances used to constrain the SEM. Abbreviations: Genomic SEM, genomic structural equation modeling; IOP, intraocular pressure; IOPcc, corneal-compensated intraocular pressure; POAG, primary open-angle glaucoma; SNP, single-nucleotide polymorphism.

**Figure 2.**
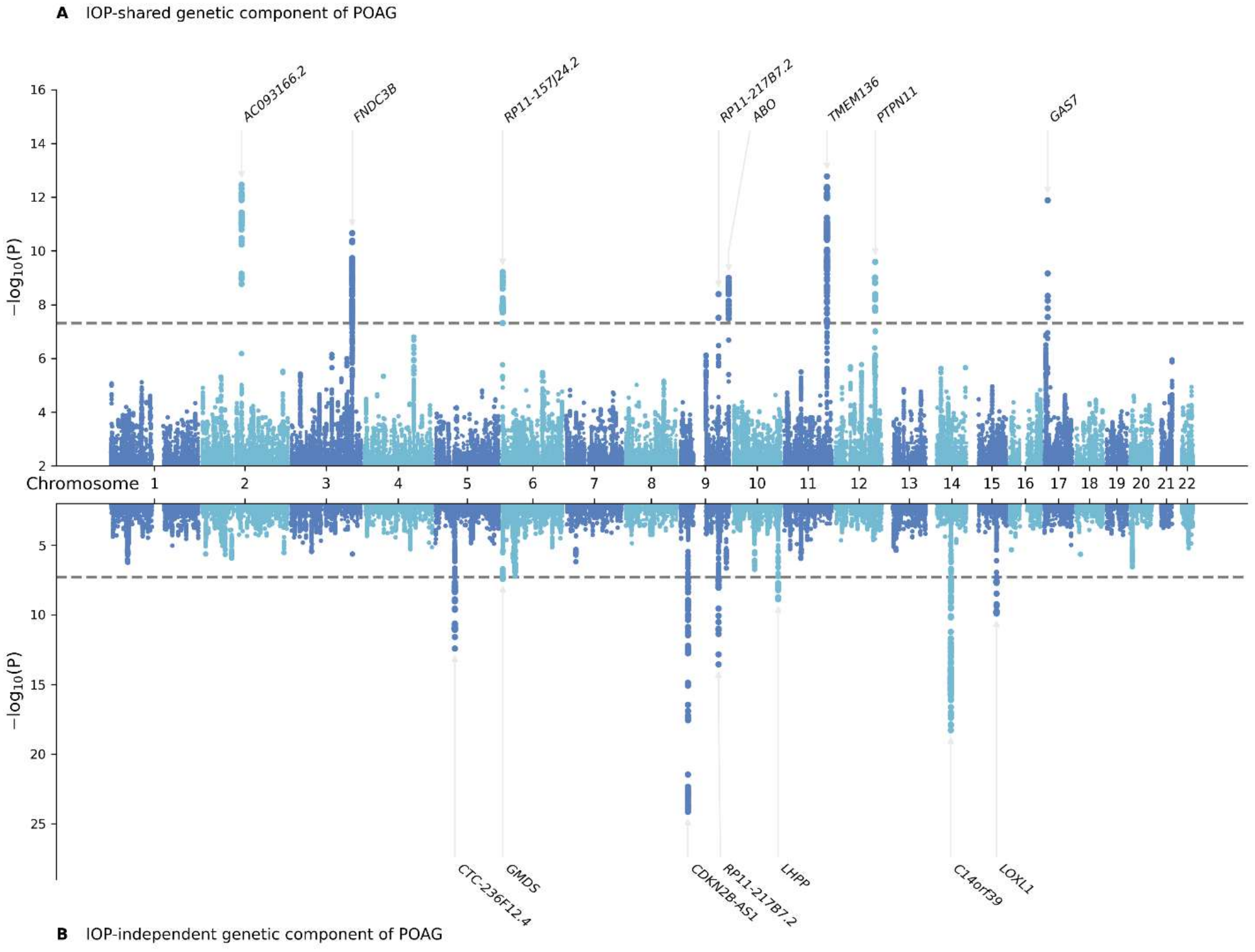
Genome-wide association results for the IOP-shared and IOP-independent genetic components of POAG. Miami plot showing GWAS-by-subtraction results for the IOP-shared (A) and IOP-independent (B) components of POAG. SNPs are ordered by chromosome and genomic position, and the y-axis shows −log₁₀(*P*). The dashed lines indicate the genome-wide significance threshold (*P* = 5 × 10⁻⁸). Labels indicate the nearest genes to independent lead SNPs. Abbreviations: IOP, intraocular pressure; POAG, primary open-angle glaucoma; SNP, single-nucleotide polymorphism.

**Table 1.** Genome-wide significant lead variants for the IOP-independent component of POAG.

| **SNP** | **CHR: POS** | **A1** | **A2** | **MAF** | **BETA** | **SE** | ***P*** | **Nearest gene** | **IOP** | **POAG** | **NTG** |
|---|---|---|---|---|---|---|---|---|---|---|---|
| rs61275591 | 5: 55775556 | A | G | 0.31 | 0.260 | 0.036 | 3.79×10<sup>−13</sup> | *CTC-236F12.4 / MAP3K1* | 0.87 | 5.96×10<sup>−14</sup> | 9.32×10<sup>−4</sup> |
| rs7759192 | 6: 1954508 | A | G | 0.18 | −0.222 | 0.040 | 3.78×10<sup>−8</sup> | *GMDS* | 0.056 | 1.12×10<sup>−9</sup> | 3.45×10<sup>−18</sup> |
| rs1412830 | 9: 22043612 | T | C | 0.09 | −0.529 | 0.051 | 7.17×10<sup>−25</sup> | *CDKN2B-AS1* | 0.11 | 1.67×10<sup>−27</sup> | 3.11×10<sup>−73</sup> |
| rs2472493 | 9: 107695848 | A | G | 0.49 | −0.255 | 0.033 | 2.76×10<sup>−14</sup> | *RP11-217B7.2 / ABCA1* | 1.80×10<sup>−7</sup> | 1.13×10<sup>−19</sup> | 1.45×10<sup>−21</sup> |
| rs61870251 | 10: 126284415 | C | A | 0.21 | 0.227 | 0.037 | 1.32×10<sup>−9</sup> | *LHPP* | 0.66 | 2.30×10<sup>−10</sup> | 5.77×10<sup>−7</sup> |
| rs1254276 | 14: 60847001 | C | T | 0.22 | −0.362 | 0.041 | 5.17×10<sup>−19</sup> | *C14orf39 / SIX6* | 0.21 | 1.13×10<sup>−18</sup> | 3.30×10<sup>−43</sup> |
| rs35320790 | 14: 61108825 | A | C | 0.21 | −0.337 | 0.042 | 1.03×10<sup>−15</sup> | *RP11-1042B17.5 / SIX6* | 0.11 | 4.42×10<sup>−15</sup> | 1.19×10<sup>−40</sup> |
| rs56095027 | 14: 61565308 | A | G | 0.15 | −0.254 | 0.045 | 1.40×10<sup>−8</sup> | *SLC38A6 / SIX6* | 0.072 | 7.38×10<sup>−8</sup> | 1.07×10<sup>−3</sup> |
| rs893817 | 15: 74229065 | A | G | 0.48 | −0.211 | 0.033 | 1.23×10<sup>−10</sup> | *LOXL1* | 0.59 | 9.74×10<sup>−11</sup> | 3.18×10<sup>−5</sup> |

**Note:** Chromosome and base-pair positions are based on GRCh37. A1 denotes the effect allele and A2 the other allele. BETA and SE represent the effect estimate and corresponding standard error for the IOP-independent component derived from GWAS-by-subtraction. The IOP and POAG columns show the *P* values for association of each lead SNP in the corresponding input GWAS. The NTG column shows the *P* values from the multi-ethnic GWAS meta-analysis of NTG reported by Diaz-Torres et al<sup>9</sup>. Abbreviations: CHR, chromosome; IOP, intraocular pressure; MAF, minor allele frequency; NTG, normal-tension glaucoma; POAG, primary open-angle glaucoma; POS, position; SE, standard error; SNP, single-nucleotide polymorphism.

The strongest association was observed at *CDKN2B-AS1* (rs1412830; *β* = −0.529, SE = 0.051, *P* = 7.17 × 10⁻²⁵). Additional lead signals were located at or near *MAP3K1*, *GMDS*, *ABCA1*, *LHPP*, *SIX6*, and *LOXL1*, with 3 independent lead SNPs located within the broader *SIX6* region. None of the 9 lead SNPs reached genome-wide significance in the input IOP GWAS, whereas 8 reached genome-wide significance in the input POAG GWAS; the remaining variant, rs56095027 in the broader *SIX6* region, approached the genome-wide significance threshold (*P* = 7.38 × 10⁻⁸). In the multi-ethnic GWAS meta-analysis of NTG reported by Diaz-Torres et al.^9^, 5 of the 9 lead SNPs reached genome-wide significance, while the remaining 4 had *P* ≤ 1.07 × 10⁻³ (Table 1).

Sensitivity analyses were conducted by allowing genetic correlations of *r*_g_ = 0.1 or 0.2 between the IOP-shared and IOP-independent latent factors. Progressively more variants reached genome-wide significance for the IOP-independent component as the genetic correlation increased. The overall association pattern remained highly consistent with that of the primary model (Supplementary Figure 1; Supplementary Data 1).

### IOP-independent lead SNP associations are consistent across alternative GWAS inputs

The IOP-independent lead SNP associations were largely consistent when alternative GWAS inputs were used. When the primary IOP GWAS was replaced with the BirThree IOP GWAS, all 9 lead SNPs retained the same direction of effect, and 7 remained genome-wide significant.

When the primary POAG GWAS was replaced with the TPMI–MVP OAG meta-analysis, all 9 lead SNPs remained directionally concordant, with 6 showing nominal evidence of association (*P* < 0.05). Similar results were observed when both primary GWAS inputs were replaced, with all 9 lead SNPs retaining the same direction of effect and 6 remaining nominally significant.

Effect estimates were highly correlated with those from the primary analysis across the three validation analyses (Pearson *r* = 0.998, 0.966, and 0.966, respectively; Supplementary Figure 2; Supplementary Data 1).

### The IOP-shared component highlights established IOP- and glaucoma-associated loci

GWAS-by-subtraction identified 382 genome-wide significant variants associated with the IOP-shared component of POAG (*P* < 5 × 10⁻⁸), corresponding to 14 independent LD clumps and 8 FUMA-defined genomic risk loci (Figure 2; Supplementary Data 2). The associated regions largely overlapped loci previously associated with IOP or glaucoma, including *ANAPC1*, *FNDC3B*, *FOXC1*, *ABCA1*, *ABO*, *TLCD5–ARHGEF12*, the *12q24/ALDH2–PTPN11* region, and *GAS7*^14–17^. The SNP heritability (*h²*_SNP_) of the IOP-shared component estimated by LDSC was 18.8%, with no evidence of inflation of test statistics due to population structure (LDSC intercept = 1.006).

### The IOP-shared and IOP-independent components of POAG show distinct genetic correlation profiles

The IOP-independent component was inversely genetically correlated with refractive error (*r*_g_ = −0.283, *P* = 2.15 × 10⁻⁵), whereas no evidence of genetic correlation was observed for the IOP-shared component (*r*_g_ = −0.003, *P* = 0.963). Neither component showed evidence of genetic correlation with central corneal thickness (Figure 3; Supplementary Data 3).

**Figure 3.**
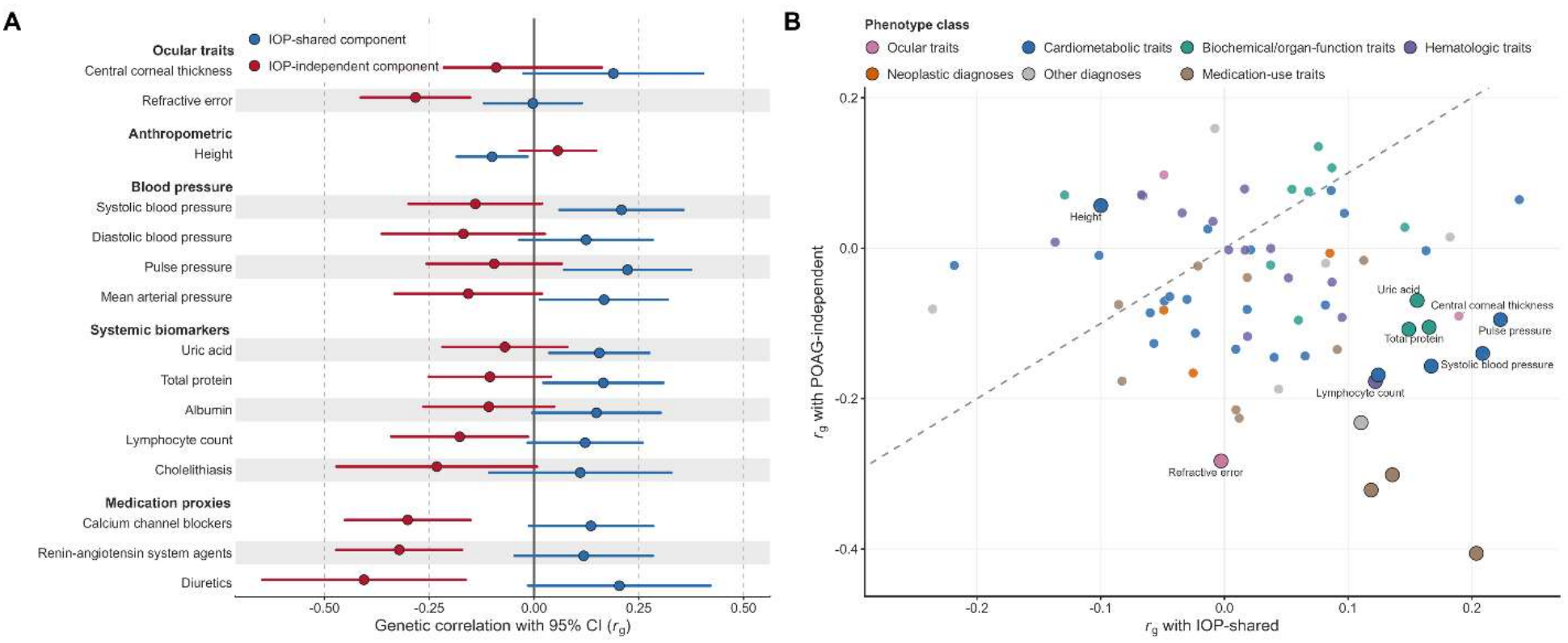
Genetic correlations of the IOP-shared and IOP-independent components of POAG with ocular and systemic traits. (A) Genetic correlations for the 2 ocular traits, together with 13 BioBank Japan phenotypes that showed nominal between-component differences (*P* < 0.05) and met the prespecified interpretation criteria; glaucoma was excluded from the display. (B) Comparison of genetic correlations with the IOP-shared and IOP-independent components across 70 BioBank Japan phenotypes meeting the interpretation criteria after exclusion of glaucoma, together with the 2 ocular traits. The dashed diagonal line indicates equal genetic correlations with the 2 components. Abbreviations: CI, confidence interval; IOP, intraocular pressure; POAG, primary open-angle glaucoma.

Among the 220 BioBank Japan phenotypes examined, paired genetic-correlation estimates for the two components were available for 190 phenotypes. Nineteen showed nominal evidence of a difference between the IOP-shared and IOP-independent components (*P* for difference < 0.05). Fourteen of these additionally met the prespecified criteria for reliable interpretation (SNP heritability *Z* score ≥ 4 and mean χ² > 1.02)^18^. After exclusion of glaucoma, the remaining 13 phenotypes are shown in Figure 3A.

Several cardiovascular and biochemical traits showed contrasting genetic correlation patterns between the two components. Systolic blood pressure (*r*_g_ = 0.209, *P* = 0.006), pulse pressure (*r*_g_ = 0.223, *P* = 0.004), and mean arterial pressure (*r*_g_ = 0.167, *P* = 0.032) were positively genetically correlated with the IOP-shared component, whereas the corresponding estimates for the IOP-independent component were negative. A similar pattern was observed for uric acid, total protein, and albumin. Lymphocyte count was inversely genetically correlated with the IOP-independent component (*r*_g_ = −0.177, *P* = 0.033), whereas the corresponding estimate for the IOP-shared component was positive but not significant. Height showed the opposite pattern, with an inverse genetic correlation with the IOP-shared component (*r*_g_ = −0.100, *P* = 0.021) and a positive but non-significant estimate for the IOP-independent component.

The largest between-component differences were observed for medication-use traits. The IOP-independent component showed inverse genetic correlations with calcium channel blocker use (*r*_g_ = −0.301, *P* = 8.35 × 10⁻⁵), renin–angiotensin system agent use (*r*_g_ = −0.322, *P* = 2.66 × 10⁻⁵), and diuretic use (*r*_g_ = −0.406, *P* = 0.001), whereas the corresponding estimates for the IOP-shared component were positive. After FDR correction across the 190 paired comparisons, between-component differences remained significant for calcium channel blocker use (Δ*r*_g_ = 0.437, FDR-adjusted *P* = 0.014) and renin–angiotensin system agent use (Δ*r*_g_ = 0.440, FDR-adjusted *P* = 0.019), highlighting distinct cross-trait genetic architectures of the two POAG components.

### Vascular endothelial cell types show the strongest association signals for the IOP-independent component in the ocular posterior segment

Cell-type analysis of the human ocular posterior segment revealed a prominent vascular endothelial pattern for the IOP-independent component (Figure 4). Across all 6 vascular endothelial (vEndo) populations, association signals were consistently stronger for the IOP-independent component than for the corresponding IOP-shared component (Figure 4D–F). Five of the 6 vEndo populations showed nominal associations with the IOP-independent component (Monte Carlo *P* < 0.05), with the strongest association observed for 20-vEndo (Monte Carlo *z* = 3.27, *P* = 0.002). No cell type reached an FDR-adjusted *P* < 0.05 for the IOP-independent component after multiple-testing correction (Supplementary Data 4).

**Figure 4.**
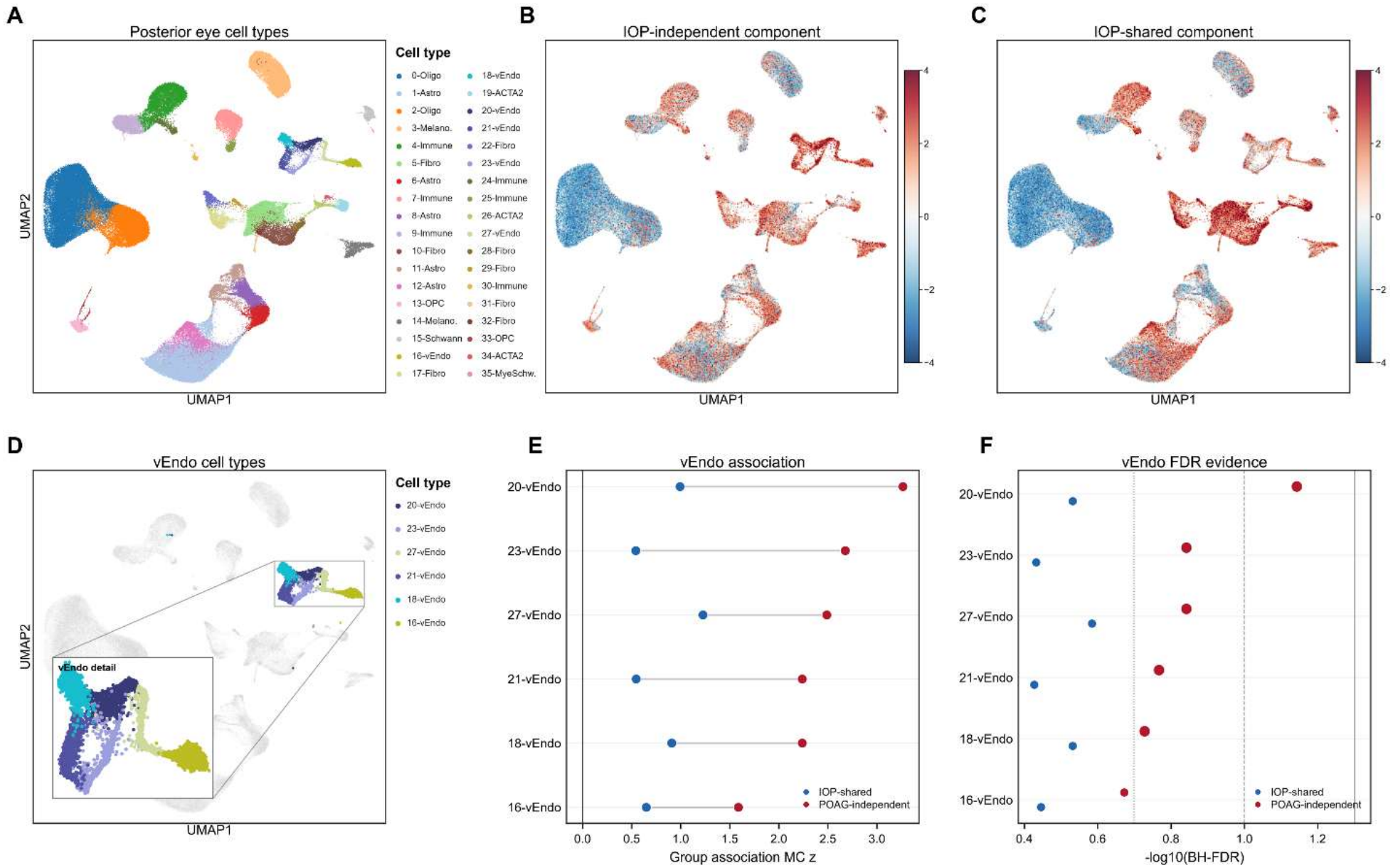
Cell-type associations of the IOP-shared and IOP-independent components in the human ocular posterior segment. A, UMAP representation of 139,978 cells assigned to 36 author-defined cell types. B, C, Cell-level scDRS scores for the IOP-independent (B) and IOP-shared (C) components. D, UMAP highlighting the 6 vEndo cell populations. E, scDRS group-association Monte Carlo *z* scores for the 6 vEndo populations for the IOP-shared and IOP-independent components. F, Corresponding −log_10_(BH-FDR) values for the vEndo populations; dashed vertical lines indicate FDR thresholds of 0.20, 0.10, and 0.05. Blue and red points in E and F indicate the IOP-shared and IOP-independent components, respectively. Abbreviations: BH-FDR, Benjamini–Hochberg false discovery rate; IOP, intraocular pressure; scDRS, single-cell disease relevance score; UMAP, uniform manifold approximation and projection; vEndo, vascular endothelial.

The IOP-shared component showed a broad cell-type enrichment pattern across stromal, glial, and immune populations in the ocular posterior segment (Figure 4C). Nine of the 36 cell types reached an FDR-adjusted *P* < 0.05, including 5 fibroblast, 2 ACTA2-positive, 1 astrocytic, and 1 immune population. The strongest associations were observed for 28-Fibro (Monte Carlo *z* = 3.88, *P* = 0.002), 26-ACTA2 (*z* = 3.77, *P* = 0.002), and 17-Fibro (*z* = 3.70, *P* = 0.003) (Supplementary Data 4).

### Immune-cell eQTL colocalization prioritizes candidate genes at IOP-independent loci

Immune-cell eQTL colocalization identified strong evidence of a shared causal variant (PP4 > 0.80) for 8 gene–cell-type combinations across 6 of the 7 IOP-independent POAG loci (Figure 5; Supplementary Data 5). The strongest colocalization was observed for *LHPP* in fraction II effector regulatory T cells (Fr. II eTreg) at the rs61870251 locus (PP4 = 0.953), followed by *LOXL1* in natural killer (NK) cells (PP4 = 0.911), *SETD9* in T helper 2 (Th2) cells (PP4 = 0.884), *GMDS-AS1* in plasmablasts (PP4 = 0.874), and *HIF1A* in neutrophils (PP4 = 0.867). Additional strong colocalizations involved *PML* in classical monocytes (PP4 = 0.828), *ABCA1* in myeloid dendritic cells (PP4 = 0.810), and *AL512329.2* in NK cells (PP4 = 0.810).

**Figure 5.**
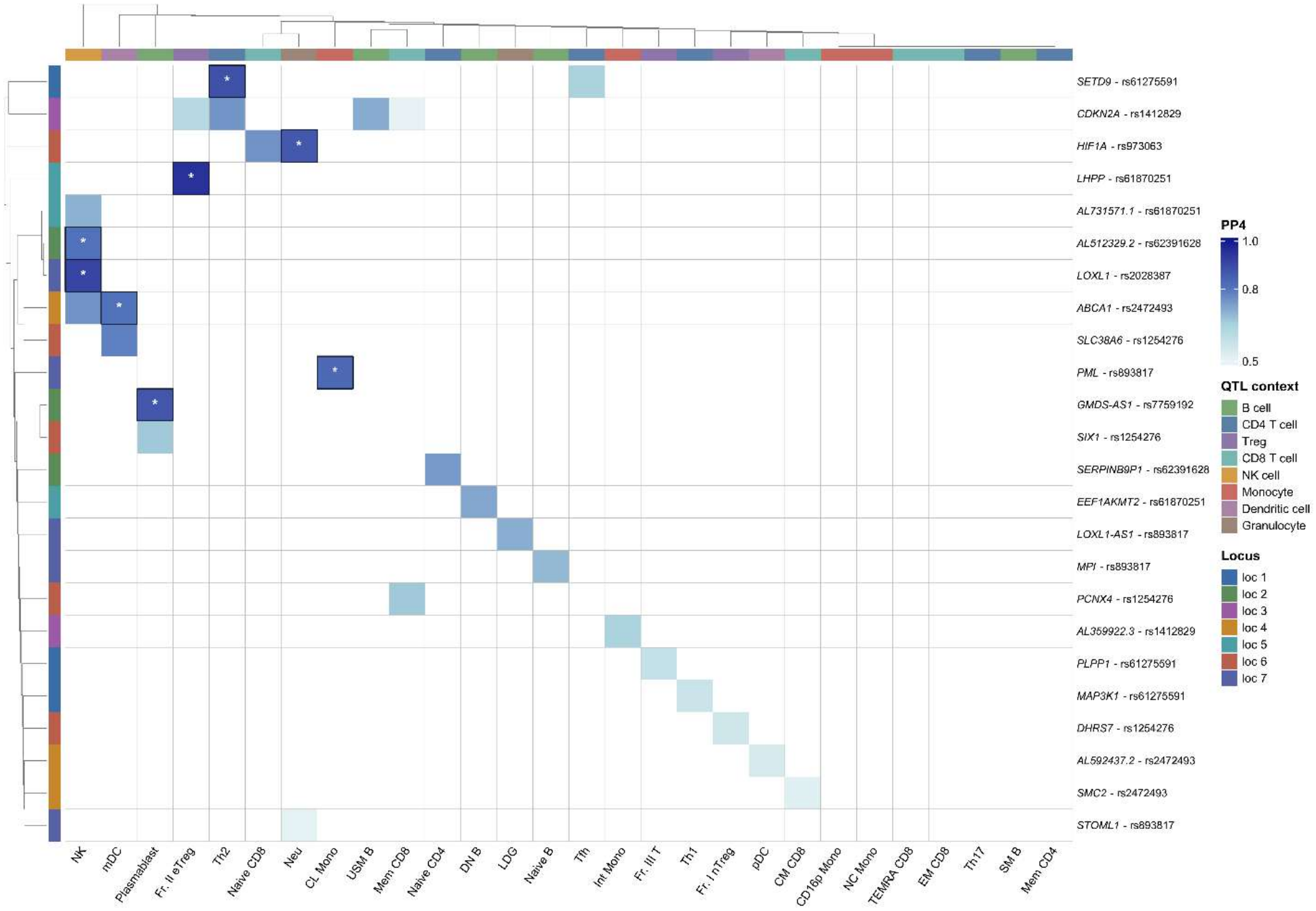
Immune-cell eQTL colocalization at IOP-independent loci. Heatmap showing colocalization between IOP-independent association signals and ImmuNexUT immune-cell eQTLs. Rows represent gene–colocalization top SNP pairs, and columns represent the 28 immune-cell subsets. Cell color indicates the posterior probability of a shared causal variant (PP4); only associations with PP4 ≥ 0.50 are displayed, and asterisks indicate strong colocalization (PP4 > 0.80). The left annotation bar denotes the FUMA-defined genomic risk locus, and the top annotation bar denotes the broad immune-cell context. Rows and columns are hierarchically clustered. Abbreviations: eQTL, expression quantitative trait locus; IOP, intraocular pressure; PP4, posterior probability of hypothesis 4.

Colocalization further refined candidate-gene prioritization within individual loci. At the rs61870251, rs2472493, and rs893817 loci, the eQTL results supported *LHPP*, *ABCA1*, and *LOXL1*, respectively, consistent with genes highlighted by positional annotation. At other loci, the strongest immune-cell eQTL evidence prioritized different candidates, including *SETD9* at the rs61275591 locus and *HIF1A* at the rs1254276 locus. No gene–cell-type combination at the rs1412830 locus met the strong-colocalization threshold, although *CDKN2A* showed recurrent moderate evidence of colocalization across 4 immune-cell subsets (PP4 = 0.503–0.750). Overall, strong colocalization signals were distributed across multiple immune-cell lineages, indicating marked cell-context specificity rather than concentration within a single immune-cell class.

### Exploratory WES follow-up in NTG

Among the 10 candidate variants observed in the WES call set, two were nominally associated with longitudinal VF decline in 27 participants with evaluable Humphrey VF data. Each additional C allele at the *SIX6* missense variant rs33912345, the effect allele for the IOP-independent component, was associated with a 0.391 dB/year more negative MD slope (*β* = −0.391 dB/year; 95% confidence interval (CI), −0.703 to −0.079; *P* = 0.0419). Similarly, each additional T allele at rs1048661 in *LOXL1* was associated with a 0.334 dB/year more negative MD slope (*β* = −0.334 dB/year; 95% CI, −0.628 to −0.041; *P* = 0.0499) (Figure 6).

**Figure 6.**
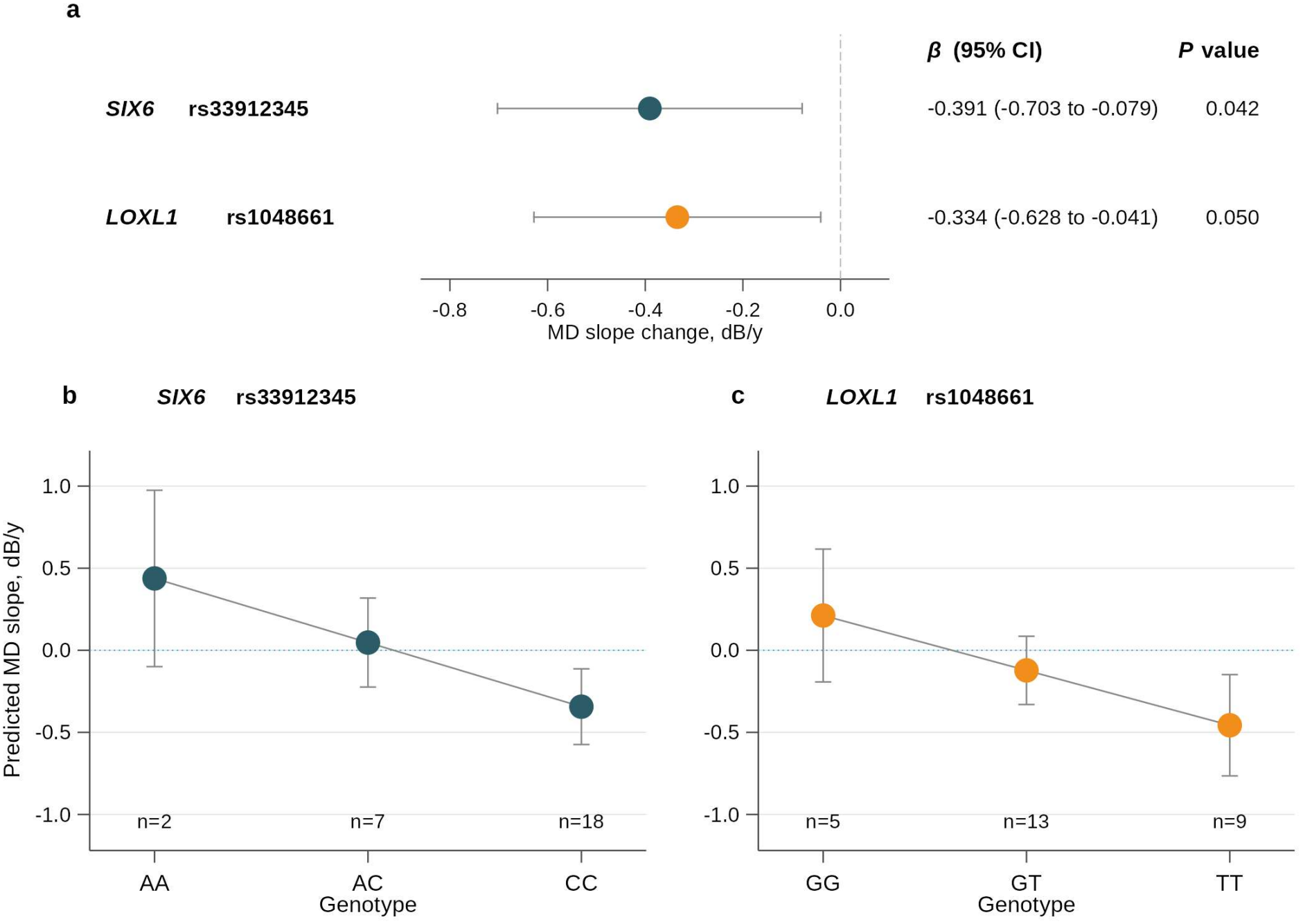
Associations of candidate variants with longitudinal visual-field progression in the NTG WES follow-up. a, Associations of the *SIX6* missense variant rs33912345 and the *LOXL1* missense variant rs1048661 with annual MD slope; points indicate *β* estimates and error bars indicate 95% CIs. b, c, Model-predicted annual MD slopes by genotype for rs33912345 (b) and rs1048661 (c); error bars indicate 95% CIs and numbers indicate participants in each genotype group. Models were adjusted for age and sex and accounted for repeated measurements within participants and eyes. Abbreviations: CI, confidence interval; MD, mean deviation; NTG, normal-tension glaucoma; WES, whole-exome sequencing.

## Discussion

In this study, we applied GWAS-by-subtraction to decompose the genetic liability of POAG in East Asians into IOP-shared and IOP-independent components. The IOP-independent component identified 9 independent lead SNPs across 7 genomic risk loci, whereas the IOP-shared component identified 14 independent association signals across 8 genomic risk loci. We further compared the two components through cross-trait genetic correlations and single-cell analyses, and used eQTL colocalization to refine the interpretation of IOP-independent loci. An exploratory WES follow-up in NTG was additionally used to examine whether selected IOP-independent variants were associated with longitudinal VF progression. These analyses characterized the two genetic components across phenotypic, cellular, regulatory, and clinical dimensions.

The strongest association in our IOP-independent GWAS was observed at the *CDKN2B-AS1* locus. Previous genotype–phenotype studies have shown that glaucoma-risk alleles at 9p21 are associated with larger vertical cup-to-disc ratio (VCDR), advanced glaucoma, and NTG, while several of the same alleles are associated with lower rather than higher IOP^19^.

The *SIX6* locus showed another prominent concentration of IOP-independent association, with 3 independent lead SNPs identified across the broader region. The earliest genetic evidence for this locus arose from optic-nerve-head morphology rather than IOP, with rs10483727 at the *SIX1/SIX6* region associated with VCDR and showing little change after adjustment for IOP^20^.

Across Asian and European populations, rs33912345 has subsequently been associated with thinner retinal nerve fiber layer (RNFL), larger VCDR, and smaller neuroretinal rim area, with several studies showing that these associations persisted after accounting for IOP or were also detectable in individuals without glaucoma^21–24^. Consistent with these findings, rs1254276, one of our IOP-independent lead variants, has also been associated with inner-retinal thickness in a large optical coherence tomography GWAS^25^.

Our exploratory WES follow-up extends the established association of SIX6 with neural structural susceptibility to longitudinal visual function. In participants with NTG, each additional C risk allele at rs33912345 was associated with a 0.391 dB/year faster decline in VF MD. The consistent association of the risk allele with thinner RNFL in individuals without glaucoma suggests that SIX6 may influence baseline neural susceptibility before clinically detectable glaucomatous damage, while the preferential involvement of superior and inferior RNFL sectors corresponds to regions that are particularly vulnerable in glaucoma^23^.

Among the lead loci identified for the IOP-independent component, rs2472493 at the *ABCA1* locus showed a strong association with the IOP-independent component (*P* = 2.76 × 10⁻¹⁴) and, notably, the strongest association with IOP among the lead variants in the input IOP GWAS (*P* = 1.80 × 10⁻⁷). Although this IOP association did not reach the conventional genome-wide significance threshold in our dataset, it is consistent with the established role of *ABCA1* in IOP regulation. The same rs2472493 variant was associated with IOP at genome-wide significance in a large multi-ancestry GWAS^15^, and functional studies have shown that ABCA1 can regulate conventional aqueous humor outflow through the caveolin-1–endothelial nitric oxide synthase–nitric oxide pathway, providing a plausible mechanism by which variation at this locus may influence IOP^26^. Thus, the persistence of a strong *ABCA1* signal after GWAS-by-subtraction should not be interpreted as evidence against an IOP-related effect, but rather suggests that its contribution to POAG susceptibility may extend beyond the component mediated through IOP.

Evidence from both genetic and experimental studies suggests that the *ABCA1* locus may also contribute to POAG independently of IOP. In a Chinese GWAS, rs2487032 near *ABCA1* remained associated with NTG^27^, while Huang et al. identified rs2472494 at the *ABCA1–SLC44A1* locus as a genome-wide significant variant for the non-IOP-dependent component of POAG using GWAS-by-subtraction^12^, together supporting an IOP-independent contribution of this locus to glaucoma susceptibility. Experimental studies further support such a pressure-independent contribution. ABCA1 is a key regulator of cellular cholesterol efflux, and *Abca1* deficiency in mice leads to retinal cholesterol accumulation and progressive, age-dependent retinal ganglion cell (RGC) loss, accompanied by abnormalities in oxidative phosphorylation, mechanistic target of rapamycin complex 1 activation, and impaired autophagy^28^. More directly, macroglia-specific loss of *Abca1* caused age-dependent RGC degeneration and visual dysfunction without an increase in IOP, together with astrocyte-driven inflammatory changes and increased RGC vulnerability to excitotoxic injury^29^. Collectively, these findings suggest that the effect of the *ABCA1* locus on POAG may involve both an IOP-related pathway through aqueous humor outflow and an additional pressure-independent pathway involving retinal cholesterol homeostasis, glial dysfunction, and RGC degeneration.

The *LOXL1* locus was identified in the IOP-independent component of POAG, suggesting that its contribution to glaucoma susceptibility may extend beyond its well-established role in exfoliation syndrome and exfoliation glaucoma^30,31^. In a large Japanese POAG GWAS, the missense variant rs1048661 reached genome-wide significance even after exclusion of exfoliation syndrome, with the T allele increasing POAG risk^32^. Our longitudinal WES follow-up showed a directionally concordant association, with increasing rs1048661 T-allele dosage associated with faster VF MD decline among patients with NTG. A plausible mechanism may involve the role of LOXL1 in maintaining the elastic-fiber architecture of the lamina cribrosa (LC). In the normal human LC, LOXL1 colocalizes with elastic fibers and contributes to their assembly and cross-linking^33^. In exfoliation syndrome, reduced LOXL1 expression is accompanied by loss and structural disruption of laminar elastic fibers, while experimental inhibition of LOXL1 impairs elastic-fiber assembly by ONH astrocytes^33,34^. These alterations may compromise the biomechanical integrity of the LC and increase the susceptibility of RGC axons to a given level of IOP^33,35,36^.

The IOP-shared component showed stronger genetic correlations with systemic blood-pressure traits, consistent with previous evidence connecting systemic pressure regulation with IOP homeostasis. Epidemiological and genetic studies have repeatedly linked higher systemic blood pressure with higher IOP, potentially through changes in ciliary-body perfusion, aqueous-humor formation, and episcleral venous pressure^37–39^. Previous GWAS-by-subtraction analyses have similarly shown genetic correlations of the IOP-dependent component with systolic blood pressure and pulse pressure, together with enrichment of vascular-related pathways^12^. Beyond its influence on IOP itself, systemic pressure regulation also shapes ocular vascular tone and ONH perfusion^40^.

The enrichment of ACTA2-positive cells, fibroblasts, and astrocytic populations further implicated vascular and biomechanical processes in the ocular posterior segment. ACTA2-positive cells in the posterior-segment atlas predominantly comprise vascular smooth muscle cells and pericytes, suggesting a role for mural-cell contractility and local microvascular regulation^41,42^. Fibroblasts and ONH astrocytes are key mechanosensitive cell populations within the load-bearing tissues surrounding the ONH^36,41,43^. IOP-induced stress and strain in the peripapillary sclera and LC can activate these cells and promote cytoskeletal and extracellular-matrix remodeling, thereby altering tissue stiffness and the local transmission of mechanical forces^36,43–48^. These findings support the involvement of both vascular regulation and connective-tissue mechanobiology in the IOP-shared component of POAG.

The IOP-independent component showed a stronger genetic relationship with refractive error, suggesting that refractive and axial-growth-related biology may contribute to glaucoma susceptibility beyond their effects on IOP. Myopic refractive error shares a genetic basis with POAG^49,50^, and axial elongation is accompanied by marked remodeling of the ONH and peripapillary tissues, including enlargement and thinning of the LC, elongation and thinning of the peripapillary scleral flange, and altered optic nerve canal geometry^51^. These structural changes can modify the distribution of stress and strain within the ONH and thereby influence the vulnerability of RGC axons to a given level of IOP^36,51^. The consistent signal across vascular endothelial populations further implicates the local vascular environment in this susceptibility.

Vascular endothelial cells contribute to ocular blood-flow regulation and autoregulation through vasoactive signaling, and endothelial dysfunction may compromise ONH perfusion and neurovascular support^52,53^. Huang et al. further showed that the IOP-independent genetic risk score was associated with 26 retinal microvascular features, including vessel density, complexity, caliber, and tortuosity^12^. Structural remodeling and vascular regulation may therefore converge at the ONH, where alterations in tissue architecture and local perfusion could jointly modify the tolerance of RGC axons to a given level of IOP^36,52,53^.

Strong eQTL colocalization signals were also detected across multiple innate and adaptive immune-cell populations, including NK cells, T-cell subsets, monocytes, dendritic cells, neutrophils, and plasmablasts. ImmuNexUT has demonstrated substantial cell-type and immunological-context specificity of eQTL effects across purified human immune-cell populations^54^, indicating that disease-associated variants can exert distinct regulatory effects depending on the cellular environment. The broad distribution of colocalization signals in our study therefore suggests that IOP-independent risk variants may operate across multiple immune-cell contexts rather than through a single immune lineage. This interpretation is supported by recent single-cell analyses of peripheral blood from patients with POAG, which identified extensive remodeling of T-cell, NK-cell, B-cell, and myeloid populations and showed that POAG risk loci can influence gene expression through cell-type-specific immune regulatory networks^55^. Experimental studies further demonstrate that peripheral immune responses, particularly T-cell responses, can contribute to sustained RGC degeneration, with retinal vascular endothelial signaling providing a potential interface between circulating immunity and the neural retina^56,57^. These findings implicate immune-regulatory processes as an additional contributor to IOP-independent susceptibility, potentially modifying retinal and optic-nerve responses to glaucomatous stress.

Several limitations should be considered. First, GWAS-by-subtraction provides a statistical decomposition of POAG genetic liability, and the IOP-shared and IOP-independent components may not correspond to completely discrete biological pathways. The separation also depends on how well the input GWAS captures IOP. Although ToMMo IOP was averaged from repeated measurements and adjusted for central corneal thickness, measurements obtained at a single examination do not capture long-term variation in IOP exposure. Second, the genetic-correlation, single-cell, and eQTL colocalization analyses prioritize relevant phenotypes, cell types, and regulatory genes but do not establish causal mechanisms, and additional effects may emerge in ocular tissues or disease-related cellular states not represented in the available datasets. Third, the WES follow-up was exploratory and included a relatively small number of participants with NTG. Despite the longitudinal design with repeated VF measurements, only 10 candidate variants were available for analysis, and the observed associations require replication in larger independent cohorts. Finally, although the East Asian ancestry-matched design addresses an important gap in glaucoma genetics, studies in additional East Asian and other ancestry populations will be valuable for assessing the generalizability of the component-specific genetic and biological features.

## Methods

### Ethics statement

Analyses of publicly available GWAS summary statistics, expression quantitative trait locus (eQTL) data, and other summary-level datasets were conducted in accordance with the data-use requirements of the respective source studies, in which ethical approval and participant consent were obtained as described in the original publications. The clinical study involving patients with NTG, including whole-exome sequencing (WES) and ophthalmic phenotyping, was approved by the Ethics Committee of the Eye Hospital, Wenzhou Medical University (approval No. KYK-2013-12). Written informed consent was obtained from all participants before enrollment and genetic analysis. The study was conducted in accordance with the Declaration of Helsinki.

### GWAS summary statistics for POAG

GWAS summary statistics for POAG were obtained from the East Asian component of the multi-ancestry GWAS meta-analysis reported by Gharahkhani et al., comprising 6,935 cases and 39,588 controls^7^. POAG was ascertained using study-specific definitions, with ICD-9/ICD-10-based criteria used in most contributing cohorts. Following study-level sample and variant quality control, genotypes in the Asian-ancestry cohorts were imputed using ancestry-matched reference samples from the 1000 Genomes Project. Association testing was performed under an additive genetic model using imputed genotype dosages, with adjustment for age, sex, and study-specific principal components.

### GWAS summary statistics for IOP

GWAS summary statistics for IOP were obtained from the discovery-stage analysis of the Community-Based Cohort (CommCohort) of the ToMMo Eye Study reported by Fuse et al., comprising 22,150 Japanese participants^14^. IOP was measured three times in each eye using a fully automated tonometer (TX-20P; Canon), and the measurements were averaged; participants with a history of glaucoma and pregnant women were excluded from the IOP analysis. Following sample and variant quality control, participants were genotyped using the Affymetrix Axiom Japonica Array v2, with genotype imputation performed using a reference panel of 3,552 Japanese individuals from the ToMMo cohort studies. IOP was corrected for central corneal thickness, and additive genetic effects were tested using BOLT-LMM, with age and sex included as covariates and population structure and relatedness accounted for in the linear mixed model.

### GWAS summary statistics for validation analyses

Three validation analyses were performed using alternative POAG and IOP GWAS inputs. For IOP, we used summary statistics from the Birth and Three-Generation (BirThree) Cohort of the ToMMo Eye Study, comprising 11,302 Japanese participants^14^. For the POAG input, we generated an alternative East Asian OAG GWAS by meta-analyzing summary statistics from the Taiwan Precision Medicine Initiative (TPMI; 2,728 cases and 307,781 controls)^58,59^ and the East Asian ancestry subset of the Million Veteran Program (MVP; 1,127 cases and 5,402 controls)^60^. Summary statistics from both datasets were harmonized to GRCh37 and aligned to the 1000 Genomes Project Phase 3 East Asian reference panel^61^. Palindromic variants, variants with imputation quality <0.8, and variants with an absolute effect-allele frequency difference >0.20 between the two datasets were excluded, and only variants available in both datasets were retained. After harmonization and quality control, 3,955,159 variants were combined using fixed-effect inverse-variance weighted meta-analysis implemented in METAL^62^. Validation analysis 1 replaced the primary CommCohort IOP GWAS with the BirThree IOP GWAS while retaining the primary POAG GWAS; validation analysis 2 replaced the primary POAG GWAS with the TPMI–MVP OAG meta-analysis while retaining the CommCohort IOP GWAS; and validation analysis 3 replaced both primary GWAS inputs with the TPMI–MVP OAG meta-analysis and the BirThree IOP GWAS, respectively.

### GWAS-by-subtraction

GWAS-by-subtraction was performed using Genomic SEM to separate the genetic effects on POAG into an IOP-shared component and an IOP-independent component (Figure 1)^10,11^. Genetic covariance between POAG and IOP was estimated by linkage disequilibrium (LD) score regression (LDSC) using East Asian ancestry-matched reference data^61,63^. In the primary model, the genetic correlation between the two latent components was constrained to zero. Associations of single-nucleotide polymorphisms (SNPs) with each latent component were estimated using Genomic SEM (version 0.0.5), with genome-wide significance defined as *P* < 5 × 10⁻⁸. Lead SNPs were identified by clumping genome-wide significant variants at an LD threshold of *r²* < 0.1 within a 250-kb window. In sensitivity analyses, *r*_g_ was set to 0.1 or 0.2 to assess the robustness of the findings to this parameter.

### Genetic correlation analyses

Genetic correlations of the IOP-shared and IOP-independent components with 220 phenotypes from BioBank Japan were assessed using GWAS summary statistics reported by Sakaue et al^64^. We additionally examined two ocular traits of interest. GWAS summary statistics for refractive error were obtained from the meta-analysis of 121,172 individuals of East Asian ancestry reported by Cheng et al^65^. Summary statistics for central corneal thickness were obtained from the meta-analysis of 8,107 individuals from five Asian cohorts reported by Iglesias et al^66^. Genetic correlations were estimated using LDSC^67^. For BioBank Japan traits, differences in genetic correlation between the two components were evaluated using the corresponding sampling covariance matrix and the delta method, with multiple testing controlled using the Benjamini–Hochberg false discovery rate (FDR).

### Cell-type enrichment analysis of the ocular posterior segment

We used the single-nucleus RNA-sequencing atlas of the human ocular posterior segment reported by Monavarfeshani et al., which profiled the optic nerve, ONH, peripapillary sclera, peripheral sclera, choroid, and retinal pigment epithelium^41^. The processed dataset used in our analysis comprised 139,978 cells assigned to 36 author-defined cell types. GWAS summary statistics for the IOP-shared and IOP-independent components were mapped to genes using Multi-marker Analysis of GenoMic Annotation (MAGMA) v1.10^68^ with East Asian LD reference data from the 1000 Genomes Project Phase 3^61^ and exclusion of the major histocompatibility complex region. Cell-level disease-relevance scores were calculated using single-cell disease relevance score (scDRS) v1.0.2^69^ with *z*-score-weighted gene sets comprising 100–1,000 genes and 1,000 control gene sets. Cell-type associations were evaluated across the 36 author-defined cell types, with Benjamini–Hochberg FDR correction applied separately for each genetic component.

### eQTL colocalization analysis

eQTL colocalization analyses were performed across the 7 genomic risk loci defined using Functional Mapping and Annotation (FUMA) for the IOP-independent component^70^. Cell-type-specific eQTL summary statistics were obtained from the ImmuNexUT resource reported by Ota et al., which profiled 28 distinct immune cell subsets from 416 individuals, including 337 patients with 10 categories of immune-mediated diseases and 79 healthy controls^54^. Variants were harmonized by rsID and allele orientation, with effect estimates reversed where necessary and unresolved or palindromic variants excluded. Colocalization was performed using the approximate Bayes factor method implemented in coloc.abf^71^, with prior probabilities of *p*₁ = 1 × 10⁻⁴, *p*₂ = 1 × 10⁻⁴, and *p*₁₂ = 1 × 10⁻⁵. Analyses required at least 10 harmonized overlapping variants. A posterior probability of hypothesis 4 (PP4) > 0.80 was considered strong evidence of colocalization.

### NTG whole-exome sequencing follow-up

Within the ongoing Wenzhou Glaucoma Progression Study (WGPS), a prospective longitudinal cohort with serial clinical and visual-field (VF) assessments as described previously^72^, participants continue to be enrolled in an ancillary WES substudy. At the time of analysis, 27 participants with NTG had provided informed consent and had evaluable longitudinal VF data for the current genotype–phenotype analysis. NTG diagnosis and longitudinal phenotyping followed the previously published WGPS protocol, with VF assessed using standard automated perimetry (Humphrey Field Analyzer 750i, Swedish Interactive Thresholding Algorithm Standard 24-2) and mean deviation (MD, dB) recorded at serial follow-up visits^72^.

Genomic DNA was obtained from peripheral blood. Exomes were captured using the Agilent V6 platform and sequenced on an Illumina NovaSeq 6000 with 150-bp paired-end reads. Reads were aligned to the GRCh37/hg19 reference genome using the Burrows–Wheeler Aligner, followed by duplicate marking with Sambamba and base quality score recalibration. Variants were called using Genome Analysis Toolkit v4.1.8.1 HaplotypeCaller, followed by joint genotyping. Of the 360 genome-wide significant variants identified for the IOP-independent component, 10 allele-compatible variants observed in the WES call set were evaluated for association with longitudinal VF MD. Linear mixed-effects models were used to test genotype-by-time interactions, with adjustment for age and sex and accounting for repeated measurements within participants and eyes. Empirical significance was assessed by ancestry-blocked permutation, followed by FDR correction across the 10 tested variants.

## Data availability

Genome-wide summary statistics for the IOP-shared and IOP-independent genetic components generated in this study are publicly available at https://doi.org/10.5281/zenodo.23432084. The primary East Asian POAG GWAS summary statistics from Gharahkhani et al. are available from the NHGRI–EBI GWAS Catalog under accession GCST90011768 (https://www.ebi.ac.uk/gwas/studies/GCST90011768). IOP GWAS summary statistics from the ToMMo Eye Study are available from jMorp under dataset TGA000014 (https://jmorp.megabank.tohoku.ac.jp/downloads). Open-angle glaucoma GWAS summary statistics used in sensitivity analyses are available from the Taiwan Precision Medicine Initiative PheWeb (PheCode 365.1; https://pheweb.ibms.sinica.edu.tw/pheno/365.1) and, for the VA Million Veteran Program, from the NHGRI–EBI GWAS Catalog under accession GCST90477663 (https://www.ebi.ac.uk/gwas/studies/GCST90477663). GWAS summary statistics for the BioBank Japan phenotypes are available at https://pheweb.jp/downloads. East Asian refractive error GWAS summary statistics from Cheng et al. are available at https://yanglab.westlake.edu.cn/re.html. Asian-ancestry central corneal thickness GWAS summary statistics from Iglesias et al. are available from Edinburgh DataShare at https://doi.org/10.7488/ds/2270. The human ocular posterior-segment single-nucleus RNA-sequencing data are available from the Gene Expression Omnibus under accession GSE236566 (https://www.ncbi.nlm.nih.gov/geo/query/acc.cgi?acc=GSE236566) and the Broad Institute Single Cell Portal under accession SCP2298 (https://singlecell.broadinstitute.org/single_cell/study/SCP2298). Immune-cell nominal eQTL summary statistics are available from ImmuNexUT (https://www.immunexut.org/; NBDC Human Database accession hum0214; dataset E-GEAD-420). eQTL summary statistics from the 1000 Chinese Pangenome project are available at https://yanglab.westlake.edu.cn/1kcp. East Asian linkage disequilibrium reference data are available from the 1000 Genomes Project Phase 3 (https://www.internationalgenome.org/data-portal/data-collection/phase3). Individual-level clinical and sequencing data from participants with NTG in the Wenzhou Glaucoma Progression Cohort are not publicly available to protect participant privacy but may be obtained from the corresponding author upon reasonable request, subject to applicable ethical approvals and data-protection requirements.

## Commercial Relationships Disclosure

Qinnan Zhu, None; Yuze Mi, None; Qiaojie Hua, None; Jinrui Zhang, None; Tao Wang, None; Chenmin Wang, None; Qiangjie Huang, None; De-Fu Chen, None; Yuanbo Liang, None;

## Supplementary Material

The Supplementary Data and Supplementary Figures are provided in separate files and uploaded separately from the main manuscript.

**Supplementary Data 1.** Lead SNPs for IOP-independent component of POAG in sensitivity analyses and validation analyses.

**Supplementary Data 2.** Genome-wide significant lead SNPs for the IOP-shared component of POAG.

**Supplementary Data 3a.** Genetic correlations of the IOP-shared and IOP-independent components of POAG with BioBank Japan phenotypes.

**Supplementary Data 3b.** Genetic correlations of the IOP-shared and IOP-independent components of POAG with ocular traits.

**Supplementary Data 4.** Cell-type associations of the IOP-shared and IOP-independent components of POAG in the human ocular posterior segment.

**Supplementary Data 5.** Immune-cell eQTL colocalization results for the IOP-independent component of POAG.

**Supplementary Figure 1.** Sensitivity analyses of the IOP-independent component under alternative latent-factor genetic correlations.

**Supplementary Figure 2.** Validation analyses of the IOP-independent component using alternative GWAS inputs.

